# PLAD: An Integrated Paper-Based DNA Extraction, LAMP Amplification, and Electro-Optical Detection Platform for Rapid Point-of-Care HPV16/18 Screening

**DOI:** 10.64898/2026.12.23.26371206

**Authors:** Mohamed Asif Shajahan, Sowbarnika Arul Senthil, Kishore Prakash, Devashree Sakthivel, Saranya Gopalakrishnan, Neha Rani Das, Sumathi Chandran, Kasthuri Vasu, Vijay Sathish Kumar Irulappan, Vidhya Amirthalingam, Revathy Mahendran, Shivananju Bannur Nanjunda, Richa Karmakar, Subramaniam Pushpavanam

## Abstract

Affordable and reliable high-risk human papillomavirus (HR-HPV) screening in resource-limited settings requires diagnostic platforms that can process diverse clinical specimens while ensuring efficient DNA recovery and accurate detection. Here, we present PLAD, an integrated point-of-care platform for HPV16 and HPV18 detection that combines sample pretreatment, paper-based DNA isolation, loop-mediated isothermal amplification (LAMP), and fluorescence detection with a portable electro-optical (EO) reader. The workflow was optimized using 300 clinical specimens, with evaluation of sample adequacy and analytical performance. Although centrifugation improved DNA recovery and sample adequacy, co-extraction of interfering biological components resulted in nonspecific amplification. Incorporating Proteinase K digestion improved DNA purity and restored amplification specificity. Further optimization through DNA quantification and dilution reduced background fluorescence and potential amplification inhibition. The optimized LAMP assay achieved a limit of detection of 100 copies/µL for both HPV genotypes. Using the optimized method in a prospective cohort (n=461), achieving an overall sample adequacy of 98.2%. Compared with standard real-time PCR assay, PLAD demonstrated 95.8% sensitivity and 99.3% specificity for HPV16, and 84.6% sensitivity and 100% specificity for HPV18 (κ = 0.91) [95% CIs]. In the histologically evaluated subset (n=47), PLAD showed complete concordance with real-time PCR, identifying both CIN3 cases. PLAD offers an integrated, rapid, and portable approach to HPV16/18 detection, with potential for decentralized cervical cancer screening in resource-limited settings.

## Introduction

Cervical cancer remains a major global public health challenge and one of the leading causes of cancer-related death among women, particularly in low- and middle-income countries (LMICs) [1,2] . Annually, an estimated 6,00,400 new cases and 2,80,000 deaths are reported worldwide [3]. The primary cause of invasive cervical carcinoma and its precursor lesions is persistent infection with high-risk human papillomavirus (HR-HPV) genotypes. Among the 14 oncogenic HR-HPV types, HPV16 and HPV18 exhibit the highest cancer-causing potential, accounting for approximately 70% of all cervical cancer cases globally [4]. Due to its longer precursor stage (5 – 20 years), cervical cancer is preventable with routine clinical screening.

To date, several screening tools are used for early detection of cervical cancer, including Visual Inspection with Acetic Acid (VIA), Liquid-Based Cytological examination (LBC-Pap smear), and HPV DNA detection. Although the World Health Organization (WHO) recommends HPV DNA detection as the preferred primary screening technique, it considers VIA and LBC Pap smear as alternative interim methods. However, the VIA test is subjective, and the LBC Pap test presents lower sensitivity outcomes compared to HPV DNA detection. These screening methods also require specialized laboratories and cytopathologists to accurately interpret results. The current gold standard for HR-HPV DNA detection is broadly based on the PCR-based molecular detection of the conserved L1 capsid gene and the E6/E7 oncogenic endpoint. This offers high sensitivity for both broad screening and high-risk oncogenic typing [5]. Gold-standard molecular assays such as Cobas^®^ HPV (Roche Diagnostics), Aptima^®^ HPV assay (Hologic), QIAscreen^®^ HPV PCR test (QIAGEN), and digene HC2 HPV DNA test (QIAGEN) offer superior sensitivity and specificity [6,7] .However, these techniques cannot be used in decentralized settings, requiring sophisticated instruments and skilled technicians. This subsequently leads to higher operational costs and therefore cannot be deployed in resource-constrained settings. Point-of-care alternatives like careHPV (QIAGEN) have developed a detection of HR-HPV using a nucleic acid hybridization assay with RNA tagged with antibodies and chemiluminescence-based detection. Though it is developed for application in low-resource settings, it still requires a high-capital cost [8]. The recent emergence of isothermal nucleic acid amplification techniques (iNAAT) offers distinct advantages over traditional PCR-based technologies for establishing rapid, accessible diagnostics. It eliminates i) the requirement for expensive instrumentation and ii) extended sample-to-result turnaround times, without compromising analytical sensitivity or specificity [9] .

Among various iNAAT platforms, Loop-Mediated Isothermal Amplification (LAMP) provides a highly reliable solution for point-of-care (POC) applications, yielding diagnostic readouts typically within 30 - 60 minutes [10] . Successful downstream LAMP amplification and reliable diagnostic outcomes depend on upstream DNA isolation. We recently developed a DNA isolation method using acidic paper, which captures DNA from the entire lysate through ethanol-assisted precipitation and adsorption [11]. Acidic paper gave a five-fold higher DNA yield than untreated filter paper. We hypothesize this is due to i) reduced electrostatic repulsion between DNA and acidic paper, ii) hydrogen bonding between the DNA phosphate backbone and the protonated surface hydroxyl groups on the acidic paper surface. This makes the method well suited for low cell concentrations.

However, variations in sample collection procedures and the amount of biological material obtained from women undergoing clinical screening are heterogeneous, and sample adequacy remains a problem even with this enhanced DNA isolation method. In this work, we address systematically the analytical challenges that arose during a pilot-scale validation (n = 300). We establish an integrated workflow for HPV 16/18 screening comprising sample pretreatment, paper-based DNA isolation, LAMP amplification, and fluorescence-based DNA detection (PLAD). We studied the effects of a centrifugation step and the addition of Proteinase K on DNA isolation yield and purity. We also studied the effect of diluting high-yield DNA samples to improve analytical sensitivity. For DNA detection, we developed a portable electro-optical reader that converts the DNA-SYBR Green complex fluorescence signal into a voltage. This device enables both DNA quantification and end-point HPV 16/18 screening with minimal user intervention (**Figure S1**).

Using this optimized protocol, we screened a new cohort for HPV 16/18 (n = 461) using our PLAD. We evaluated analytical performance with an IVD-approved real-time PCR kit and clinical performance using biopsy as the gold standard. We also compared the results of our PLAD with standard VIA and LBC Pap assays. The integrated PLAD workflow discussed in this work is critical for taking a laboratory-developed HPV16/18 screening method to screening camps and creating a real impact on health care in society.

### 2.0. Materials and Methods

#### Materials and Instruments

For DNA isolation, the lysis buffer was custom-prepared using molecular biology-grade chemicals ≥ 99% (Tris-HCl (Sigma-Aldrich), EDTA (Sigma-Aldrich), SDS (Sigma-Aldrich), and NaCl (Merck)), and all buffer components were dissolved in ultrapure de-ionized water (resistivity ≥ 18 MΩ cm), Evoqua Water Technologies (Pure Lab Ultra), India. Whatman Grade 113 filter paper (Cytiva), Proteinase K (Promega), Absolute ethanol 100% (Generic), TE Buffer (20X) were used in the developed protocol. We performed the centrifugation steps using a SPINWIN™ MC-00 Micro Centrifuge (Tarsons). For isothermal amplification, HPLC-grade primers were procured from Sigma-Aldrich Chemical Pvt. Ltd. A 2X LAMP Master Mix (Vazyme Biotech Co., Ltd., Cat. No. PL705-01), SYBR™ Green I Nucleic Acid Stain (10,000X stock; Thermo Fisher Scientific, Waltham, MA, USA), and Maxiamp PCR Tubes 0.2ml Flat Cap (Tarsons). A portable mini dry bath equipped with a heated lid (MyBlock™ HL Mini, Benchmark Scientific, Sayreville, NJ, USA). All reaction mixtures and primer dilutions were prepared using nuclease-free sterile water (Cat. No. MC1191, Promega).

The patient samples were collected using the EziPrep^®^ LBC Kit (VDNA Laboratories). For benchmarking clinical validation, an IVD-approved commercial DNA extraction kit (DNA/RNA Extraction Kit, Medsource Ozone Biomedicals Pvt. Ltd.) was used, followed by IVD-approved HPV 16 & 18 Differentiation Kit (TRUPCR® HPV HR, 3B BlackBio Dx Ltd.) using a QIAquant 96 5-Plex Real-Time PCR System (Qiagen, Hilden, Germany). For the development of the electro-optical detection setup: the optical subsystem incorporated a laser diode (Model PLT5 488HB, ams OSRAM, Premstaetten, Austria), a broad-beam LED (12V, 1.5W, generic), driven by a constant-current regulator circuit (LM317T, Texas Instruments, Dallas, TX, USA) and 475-nm and 525-nm CWL, 12.5 mm diameter, hard-coated OD 4.0 25 nm bandpass filters (#87-776 and #87-777, Edmund Optics, Barrington, NJ, USA). Fluorescence signal acquisition using a silicon photodiode (Model S2386-8K, Hamamatsu Photonics, Hamamatsu, Japan). The detection circuit comprised a low-noise operational amplifier used as a transimpedance amplifier (OPA320, Texas Instruments, Dallas, TX, USA) and an instrumentation amplifier (INA114AP, Burr-Brown/Texas Instruments, Dallas, TX, USA). Data acquisition was handled by a microcontroller (Arduino Uno R3, Smart Projects, Strambino, Italy), with results displayed in real time on a 16×2 LCD screen (I2C LCD, generic).

### 2.1. Clinical Specimen Collection and Study Design

The present study included 761 women aged 25-55 years attending the Gynaecology outpatient department of the Institute of Obstetrics and Gynaecology (IOG), Government Hospital for Women and Children, Madras Medical College, Egmore, Chennai. This work is an on-site, prospective, cross-sectional diagnostic accuracy study to evaluate the performance and applicability of the PLAD point-of-care platform. Participants were enrolled using a consecutive sampling method from April 2025 to August 2026.

Cervical specimens were first collected from the study participants using an endocervical brush and immediately suspended in EziPrep® LBC kit preservation medium. This serves as a basis for PLAD, real-time PCR, as well as LBC Pap smear tests. **Figure. S2** represents a detailed study design. **Figure S2A** shows the assay optimization and paper-based extraction validation, which is described in **section 2.2**. After the LBC sample collection, the study cohorts will be subjected to Visual Inspection with Acetic Acid screening. Those who tested positive for VIA/HPV DNA infection will be advised to undergo a Colposcopy investigation by their respective consultant gynecologist. In instances where structural abnormalities suggestive of precancerous/neoplastic changes were suspected in colposcopy, a cervical biopsy would be performed, which would be further processed for histopathological examination (**Figure S2B**). Ethical approval was obtained from the Institutional Ethics Committee (IIT Madras Approval No: IEC/2024-02/PS/06, Madras Medical College Approval No: IEC-MMC/Approval/06042025), and written informed consent was secured from all participants prior to sample collection. PLAD was performed directly in the IOG hospital, and real-time PCR reference standard determinations were performed in the IITM campus independently to avoid diagnostic validation bias.

### 2.2. Optimization of the proposed DNA extraction protocol

Total genomic DNA was extracted from cervical samples using our paper-based DNA extraction system. Initially, 300 samples were used to optimize the proposed methodology by evaluating three distinct pre-treatment conditions (n = 100 per condition): A) direct extraction without centrifugation and proteinase K, (B) extraction via prior centrifugation and no Proteinase K, and (C) extraction incorporating prior centrifugation and proteinase K (**Figure S2A)**. This was used to identify the most efficient pre-treatment approach, and it was used to isolate DNA from the remaining samples.

Typically, DNA isolation consists of centrifuging a 2 mL aliquot of the preserved patient sample at 2,012 x g for 5 minutes. 1800 µL of the supernatant was discarded, and the remaining 200 µL of the concentrated cell sample was lysed by the addition of 200 µL of Lysis Buffer (**Table S1**) with 2 µl of proteinase K (20 mg/ml). The tubes were incubated at 55°C for 10 minutes. To extract DNA, a 5-mm circular disc of Whatman Grade 113 cellulose filter paper was placed directly into the prepared cell lysate. 1200 µL of 100% ethanol was used to precipitate the DNA from the aqueous solution. The surface charge of the paper matrix facilitated the DNA adsorption onto the paper. The DNA-bound paper disc was then subjected to two wash cycles with 600 µL of 70% ethanol per wash, and the recovered DNA was subsequently eluted in 50 µL of 1X Tris-EDTA Buffer. The integrity of the extracted DNA was quantified using a microvolume spectrophotometer.

### 2.3. Primer Designing

The LAMP primer sets specific for the internal control β-actin were designed against the Homo sapiens actin beta sequence (NM_001101.5) using PrimerExplorer V5. (https://primerexplorer.eiken.co.jp/lampv5e/index.html) The primer sets for HPV16 and HPV18 were taken from [12]. The primer sequences are provided in **Table S2**. For β-actin, the designed primers were validated in silico using Primer-BLAST [13] to assess their specificity, cross-reactivity, and propensity to form primer dimers and secondary structures, which can affect primer annealing to the target region. Furthermore, the HPLC-grade primers were procured from Sigma-Aldrich Chemical Pvt. Ltd.

### 2.4. Design and Fabrication of the Portable Electro-Optical Device

The device housing and all internal components were designed in Autodesk Fusion 360 (version 2602.1.25, Autodesk Inc.) and fabricated by 3D printing via fused deposition modeling (FDM). The internal chassis components were printed in non-reflective black polylactic acid (PLA) to construct a fully sealed optical chamber that protects the optical paths, ensuring that the fluorescence signal remained unaffected by interference from ambient light. The optical module is configured, such that the emitted light is perpendicular to the excitation light source (**Figure S3**). The light source with a continuous-wave output power excites the intercalating Dye - DNA complex (SYBR Green I) present in the 0.2ml polypropylene PCR tubes in the sample chamber. The fluorescence emitted from the sample chamber passes through a 525nm bandpass filter placed at 90° relative to the excitation axis. This helps block the scattered excitation light, and the filtered signal is captured by a high-sensitivity silicon photodiode.

The internal electronic components were divided into two custom printed circuit board (PCB) modules: a) light source excitation circuit and b) photodetection circuit. The excitation circuit regulates the light source current to maintain stable light illumination intensity. The detection circuit converts the photo current form the photodetector into a linear analogue voltage output using a low noise transimpedance amplifier (TIA) followed by an instrumentation amplifier conditioning stage (**Figure S4**). This conditioned signal is routed from the detection module output (*V_out_*) to the internal 10-bit analogue-to-digital converter (ADC) of a microcontroller, which digitizes the voltage readings into numerical fluorescence intensity values for real-time display on LCD display. For optimization, we used the HPV18 amplified DNA to study the effect of different light sources to obtain high differential fluorescence intensity (Δ*FI*) as given in equation 1.

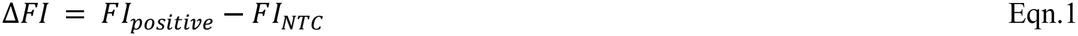

### 2.5. Analytical Performance and Clinical Validation of the PLAD platform

#### A) Analytical performance

To evaluate the analytical performance of the extracted DNA and validate the clinical reliability of our developed PLAD platform, patient samples were analyzed using the loop-mediated isothermal amplification assay (LAMP) alongside a gold-standard real-time PCR reference assay. The primary LAMP assay, designed to identify HPV-16 and HPV-18 strains, was carried out in an initial reaction volume of 10 µL. This mixture contained 5 µL of 2X LAMP Master Mix (**Table S2**), 1 µL of 10X primer mix, 3 µL of sterile water, and 1 µL of the extracted patient DNA template. To this, 10 µL of fluorescent indicator dye (100X SYBR™ Green I) was added to the tube, and the reaction was incubated in a heat block at 65 °C for 30 minutes. The electro-optical device quantified assay outcomes; successful amplification yielded bright green fluorescence, whereas negative samples emitted little to no fluorescence. Amplification of β-actin represents the sample’s adequacy and evaluates assay validity; the calculation formulas are detailed in Supplementary Section S1 (**Eq. S1**). The EO device detection threshold limit for classifying positive and negative samples was determined by comparing electro-optical voltage signals (mV) against Real-Time PCR outcomes in control cell line samples (HPV16/18 DNA) using Youden’s J statistic (**Eq. S2**).

To benchmark the PLAD system’s analytical performance against reference real-time PCR results, we performed cross-tabulation matrix analyses to compute analytical sensitivity, specificity, positive predictive value (PPV), negative predictive value (NPV), and overall analytical accuracy (**Eqs. S3 - S7)**. To evaluate analytical performance (AUC) across target HPV genotypes, Receiver operating characteristic (ROC) curve analysis was performed. Furthermore, statistical concordance and binary classification robustness between the PLAD platform and real-time PCR were quantified using Cohen’s Kappa coefficient (κ) and the Matthews correlation coefficient (MCC) (**Eqs. S8 and S9**). All statistical analyses and ROC curve generation were executed using R (version 4.6.0)

#### B) Assay Repeatability, and Reproducibility

Intra-operator precision was determined by evaluating technical replicates (n = 8) of both positive controls (HPV18 target) and negative controls (nuclease-free water) processed by a single operator across identical runs. Quantitative precision was assessed by calculating the percent coefficient of variation (%CV) (**Eq. S10**). Qualitative assay repeatability was simultaneously verified by agarose gel electrophoresis concordance across all replicate runs.

Inter-operator reproducibility was assessed using a blinded cohort of n = 55 clinical samples. Testing was independently performed by two operators (Operator 1 and Operator 2) under identical standard operating conditions. Sample readouts were classified as positive or negative based on an established fluorescence threshold cutoff. Inter-operator agreement was quantified using Percent Overall Agreement (POA), Percent Positive Agreement (PPA), Percent Negative Agreement (PNA), and Cohen’s Kappa (κ) coefficient with 95% confidence intervals (**Eqs. S11 - S13**).

#### C) Clinical performance

To benchmark the molecular detection performance of the PLAD system across the screening modalities, cohorts of VIA, LBC (Pap smear), and biopsy were evaluated. For visual inspection with acetic acid (VIA), 5% diluted acetic acid was applied to the cervix and evaluated by the healthcare workers. For LBC (Pap smear), preserved specimens were processed on a Nanocyt processor to prepare dual smear glass slides, which were fixed in 95% ethanol and stained with Papanicolaou stain. Cytological smears were examined under a compound light microscope (Model Cx21i, Olympus Corporation). The smears were classified as Negative for Intraepithelial Lesion or Malignancy (NILM) (**Figure S5A**), Low-Grade Squamous Intraepithelial Lesion (LSIL) (Figure S5B), or High-Grade Squamous Intraepithelial Lesion (HSIL) following the Bethesda Pathological Guidelines [14]. For histopathological validation, excised cervical tissue biopsies were fixed in 10% neutral buffered formalin. These were processed using an automated tissue processor (Leica Biosystems) and embedded in paraffin blocks. Thin sections (3-4μm) were cut using a rotary microtome (Leica Biosystems), mounted on slides, and stained with H&E for 20 minutes. Histopathology slides were evaluated for dysplastic alterations and classified as non-pathogenic/low-grade (≤CIN1) or high-grade precancerous/cancerous lesions (≥CIN2). All cytological and histopathological slides were carefully examined by two independent pathologists with > 20 years of experience in gynecologic oncopathology. The molecular diagnostic performance of PLAD was further validated along with reference real-time PCR and histopathology gold standards to determine relative clinical sensitivity and specificity across all evaluated cohorts (**Eq. S14 and S15**).

### 2.6. Statistical Analysis and Software

Statistical data analysis was conducted using R (v. 4.6.0). Non-parametric continuous data were compared using the Mann-Whitney U test, with effect sizes reported as rank-biserial correlations (r_biserial_). All statistical data were expressed as mean ± SD unless otherwise stated; box plots show the mean, median and quartiles 1 and 3 for the box limits, and whiskers extend to 1.5 times the interquartile range. Sample sizes are reported in figure legends, with exact p-values indicated as follows: not significant (NS) p-values >0.05, * p-values <0.05, ** p-values <0.01, *** p-values <0.001, and **** p-values <0.0001, unless otherwise specified. All the formulas were in supplementary section S1.

### 3.0. Results and Discussion

### 3.1. Optimization of Sample Pre-treatment for Paper-based DNA isolation

Proper sample pre-treatment is crucial for addressing the heterogeneity observed during clinical sampling and ensuring successful downstream isothermal amplification and detection. In this work, we evaluate the sample pre-treatment protocol, specifically centrifugation and Proteinase K digestion, on our recently developed paper-based DNA isolation platform [11] utilizing acid-pretreated cellulose paper. The effects of these operational parameters were studied systematically to determine DNA isolation efficiency and its downstream amplification.

#### Effect of Centrifugation

The impact of the centrifugation step on the purity and yield of DNA, the amplification efficiency of the internal control (IC) gene, as well as detection of HPV 16 and 18, was studied. Two sets of 100 samples were processed without and with centrifugation. For this optimization, we used paper-based DNA isolation, loop-mediated isothermal amplification and agarose gel-mediated detection of amplification. For validation, we employed a commercial DNA isolation kit and IVD-approved real-time PCR as a reference test for detection of HPV 16 and 18. **Table 1** compares the effect of centrifugation on the validity and performance of our paper-based DNA detection relative to the reference test. In the absence of a centrifugation pre-treatment, the method showed a strong analytical sensitivity of 83.3% and specificity of 100% for HPV 16 and 18 detection. Sensitivity and specificity were defined as the assay’s ability to identify true positive and true negative samples, respectively, compared to the reference test. However, we obtained only a 52% assay validity rate, as 48 samples showed failures of internal control amplification.

**Table 1.** Effect of centrifugation pre-treatment on analytical performance and internal control validation of Paper-based DNA detection of HPV 16 and 18, in comparison with a reference standard, combining commercial DNA isolation and real-time PCR.

| Paper-based DNA detection |  | Reference Test (Real-time PCR) |  |  |  |  | Analytical Sensitivity | Analytical Specificity |
|  |  | IC | Assay Validity | HPV 16 and 18 |  |  |  |  |
|  |  |  |  | + | - | Total |  |  |
|---|---|---|---|---|---|---|---|---|
| Without centrifuge | + | 52 | 52 % (52/100) | 5 | - | 5 | 83.3% | 100 % |
|  | - | 48 |  | 1 | 46 | 47 |  |  |
| Total |  | 100 |  | 6 | 46 | 52 |  |  |
| With centrifuge | + | 93 | 93% (93/100) | 3 | 36 | 39 | 60 % | 59.1 % |
|  | - | 7 |  | 2 | 52 | 54 |  |  |
| Total |  | 100 |  | 5 | 88 | 93 |  |  |

To address the large amplification failures, we studied the effect of centrifugation on DNA extraction efficiency. **Figure 1** shows the effect of centrifugation on DNA extraction metrics. Incorporating a centrifugation step resulted in a statistically significant increase in total DNA yield (Mean ± SD: 207± 353.4 ng/µL) compared to samples processed without centrifugation (Mean ± SD: 9.9 ± 5.5 ng/µL) (Mann-Whitney U test W = 1471.50, p < 0.0001, r_biserial_ = −0.71). Also, no significant effect of centrifugation on DNA purity (A260/280 ratio) (Mann-Whitney U test, W = 5531.00, p = 0.19, r _biserial_ = 0.11) was observed between the two groups. Therefore, we conclude that centrifugation substantially enhances only the DNA recovery, not the purity.

**Figure 1.**
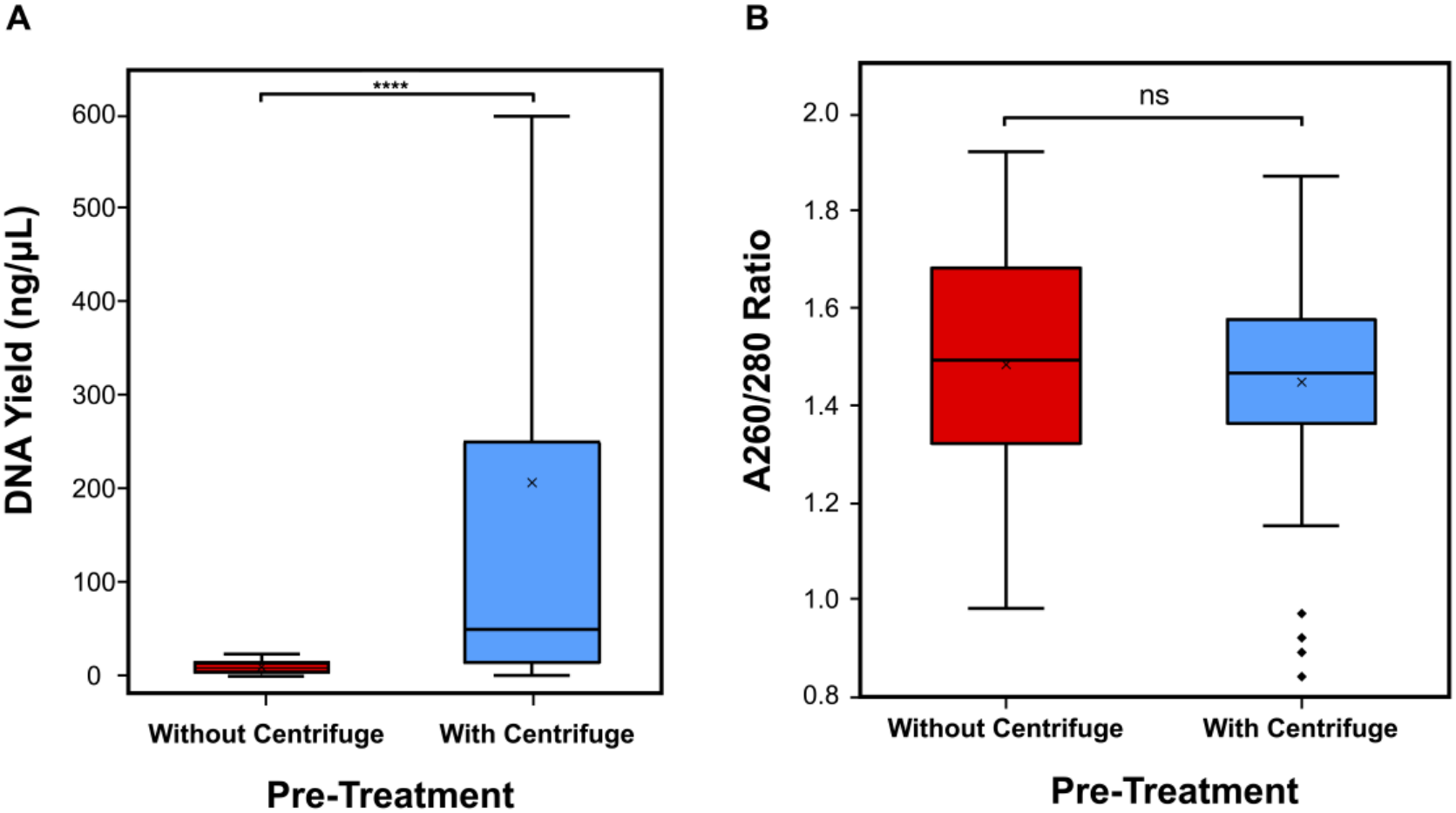
Effect of centrifugation on DNA extraction yield and purity. Boxplots represent the distribution of DNA metrics with and without a centrifugation pre-treatment step. **(A)** The average DNA yield was significantly higher following centrifugation (Mean ± SD: 207 ± 353.4 ng/µL) compared to samples processed without centrifugation (Mean ± SD: 9.9 ± 5.5 ng/µL); **** denotes p < 0.0001. **(B)** DNA purity remained below optimal for both centrifuged (Mean ± SD: 1.44 ± 0.26) and non-centrifuged samples (Mean ± SD: 1.48 ± 0.21), with no significant difference observed between the two groups.

The introduction of a centrifugation step in paper-based DNA detection successfully increased the assay validity (Internal control amplification) to 93% (**Table 1**). However, the increased DNA concentration due to the centrifugation step affected the analytical performance. It impacted the overall assay reliability (**Table 1 & Figure 1**), reducing analytical sensitivity and specificity to 60% and 59.1%, respectively. Furthermore, the positive predictive value, defined as the proportion of positive assay results that are actually true positives, decreased to 7.69%, indicating negligible analytical reliability. This could be attributed to the co-concentration and co-extraction of background materials, such as mucin protein networks and non-target nucleic acids from host microbes, along with the target nucleic acids during the centrifugation step. This would promote non-specific amplification and result in false positives, leading to lower analytical accuracy [15]. To overcome this challenge, we investigated the effect of incorporating a Proteinase K digestion step in our sample pre-treatment protocol.

#### Effect of Proteinase K

To assess the efficacy of Proteinase K, another independent set of 100 clinical samples was evaluated using the pre-treatment combining centrifugation and Proteinase K. For this, Proteinase K was incorporated into the crude cell lysate along with the lysis buffer. **Figure 2** shows the comparison of DNA yield and purity between samples processed with centrifugation and with and without Proteinase K. In **Figure 2**A, we see that the introduction of Proteinase K retains high DNA yield (Mean ± SD: 222 ± 341 ng/µL). There is no statistical difference in total DNA recovery compared with the centrifugation-only step (Mean ± SD: 207 ± 353 ng/µL). Interestingly, the addition of proteinase K showed a remarkable improvement in DNA purity. As shown in Figure 2B, the DNA purity (A260/280 ratio) significantly improved from 1.44 ± 0.21 up to a significant value of 1.76 ± 0.22 (Mann-Whitney U test, W=1022.50, p<0.0001, r_biserial_ = −0.80). This striking shift towards an ideal DNA purity range of 1.8 proves that Proteinase K effectively degrades the interfering background protein networks.

**Figure 2.**
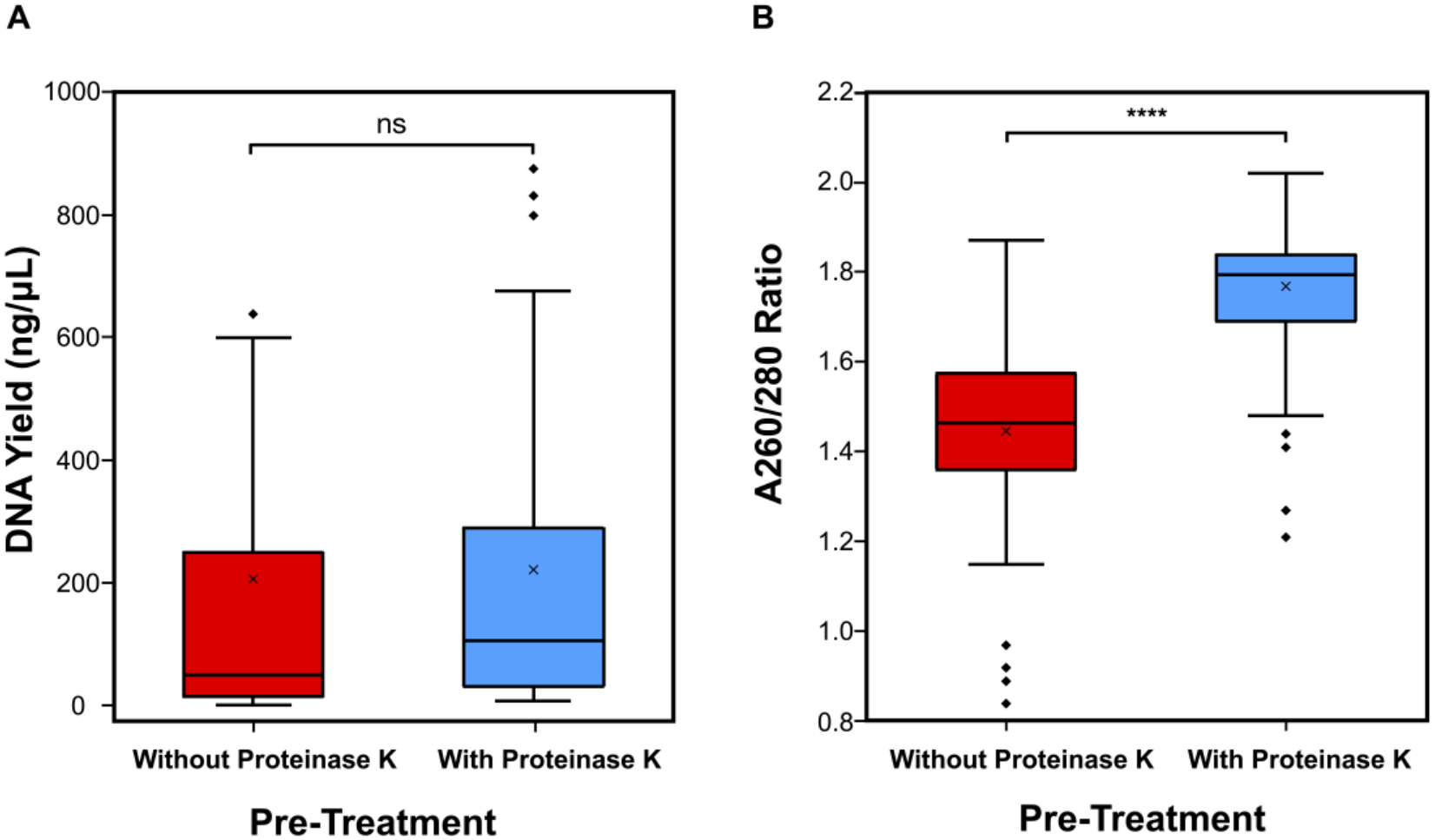
Impact of Proteinase K pre-treatment on DNA extraction yield and purity. Boxplots representing the distribution of DNA metrics with and without a Proteinase K pre-treatment step. **(A)** DNA yield showed no significant difference (ns) between samples processed with Proteinase K (Mean ± SD: 222 ± 341 ng/µL) and those without (Mean ± SD: 207 ± 353.4 ng/µL). **(B)** DNA purity, measured via the A260/280 ratio, was significantly improved following the addition of Proteinase K (Mean ± SD: 1.76 ± 0.22) compared to samples without the enzyme (Mean ± SD: 1.44 ± 0.21); **** denotes p < 0.0001.

**Table 2** compares the analytical performance of paper-based DNA detection with and without Proteinase K, with a reference test. The assay validity rate reached 99%, thereby retaining the strength of the centrifugation pre-treatment step. Importantly, the addition of Proteinase K digestion increased analytical specificity from 59.1 % to 97.7%, successfully resolving the non-specific amplification and improving analytical accuracy. Notably, the false-positive cases dropped from 36 to 2, clearly revealing the impact of Proteinase K addition on the non-specific amplification. Furthermore, the positive predictive value (PPV) improved from 7.69% to 75.00%, while the negative predictive value (NPV) remained almost the same. These key outcomes demonstrated that integrating Proteinase K in the pre-treatment step leads to achieving substantial analytical reliability with the reference standard. This also reduced the number of false positives. However, the analytical sensitivity of the Paper-based DNA detection still remained a modest 66% in comparison to the real-time PCR reference standard. We hypothesize that the lower analytical sensitivity is due to a) higher LOD of the LAMP assay for HPV16 and HPV18, b) higher initial DNA concentration, and c) impurities associated with the eluted DNA.

**Table 2.**
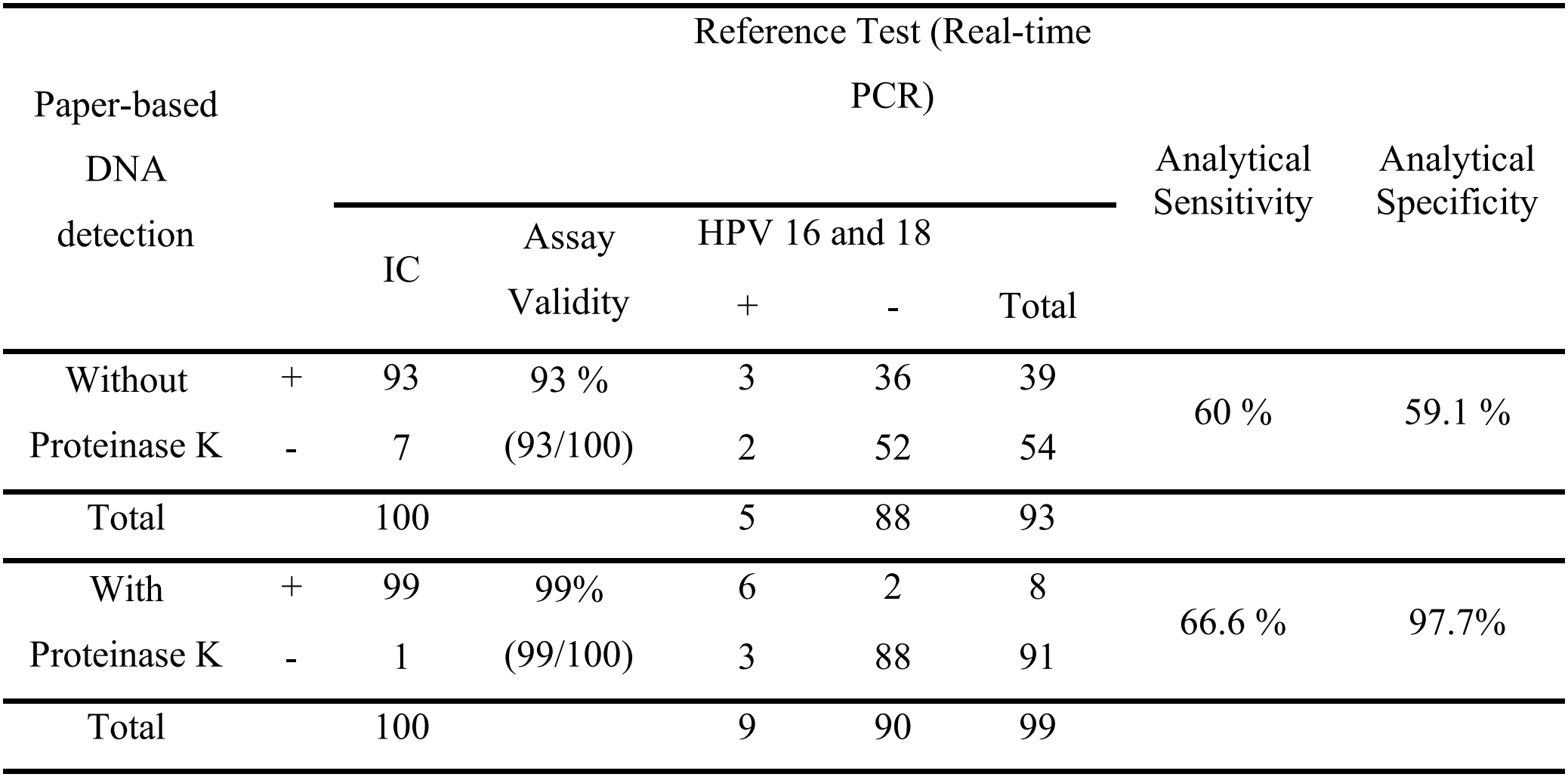
Performance of LAMP compared to the real-time PCR reference standard with and without proteinase K pretreatment.

| Paper-based DNA detection |  |  |  | Reference Test (Real-time PCR) |  |  | Analytical Sensitivity | Analytical Specificity |
|  |  | IC | Assay Validity | HPV 16 and 18 |  |  |  |  |
|  |  |  |  | + | - | Total |  |  |
|---|---|---|---|---|---|---|---|---|
| Without Proteinase K | + | 93 | 93 % (93/100) | 3 | 36 | 39 | 60 % | 59.1 % |
|  | - | 7 |  | 2 | 52 | 54 |  |  |
| Total |  | 100 |  | 5 | 88 | 93 |  |  |
| With Proteinase K | + | 99 | 99% (99/100) | 6 | 2 | 8 | 66.6 % | 97.7% |
|  | - | 1 |  | 3 | 88 | 91 |  |  |
| Total |  | 100 |  | 9 | 90 | 99 |  |  |

To resolve this and to obtain higher analytical sensitivity and specificity, we further investigated: (a) quantifying the initial concentration of the template DNA, (b) establishing the analytical limit of detection (LoD) of the assay using a portable custom-built electro-optical device. This device can be utilized for determining initial template DNA concentration and also act as an integrated point-of-need end-point readout fluorescence platform. This protocol enables us to monitor the high-yielding sample and allows us to systematically dilute to an optimal range if required, to obtain high analytical sensitivity for the point-of-need application.

### 3.3. Development and optimization of electro-optical device

To facilitate the quantification of initial template DNA concentration and provide an integrated point-of-need readout for the LAMP assay, an in-house electro-optical (EO) fluorescence detector was developed as shown in **Figure 3A**. **Figure 3B** details the internal connection and optical assembly of the EO device. Operating on fluorescence detection principles, the device excitation circuit drives the laser diode which excites the SYBR Green I dye intercalated within the amplified DNA products. The resulting emission light passes through an optical filter, which blocks excitation light. Photodiode converts the optical signal into an analog voltage that is processed by a microcontroller that displays the results on an LCD screen. The EO device is optimized according to the PLAD platform requirements. First, the optical excitation source was selected based on its spectral compatibility with the fluorescent intercalating dye (SYBR Green I). Three excitation light sources were evaluated: a) an LED with an excitation filter (λ_pass_ ≈ 475/25 nm), b) an LED without an excitation filter, and c) a cyan-blue laser diode without an excitation filter. The Spectral analysis of the light source revealed that the laser diode provided a superior spectral match (64% excitation efficiency), with a peak wavelength of 490.254 nm, close to the SYBR Green I absorption maximum (497nm). In contrast, the broad-beam LED sources achieved an excitation efficiency of only 20% at the required wavelength (**Figure 3C**). Experimental signal validation confirmed these findings when tested at a fixed power level of 2.5 mW. The focused laser diode yielded a high fluorescence difference of ∼79.8 mV for positive samples, significantly outperforming both LED configurations, which generated signals of approximately ∼34.2 mV and ∼23.6 mV. The laser source also helped avoid the high background noise introduced by unfiltered LEDs (**Table 3**).

**Figure 3.**
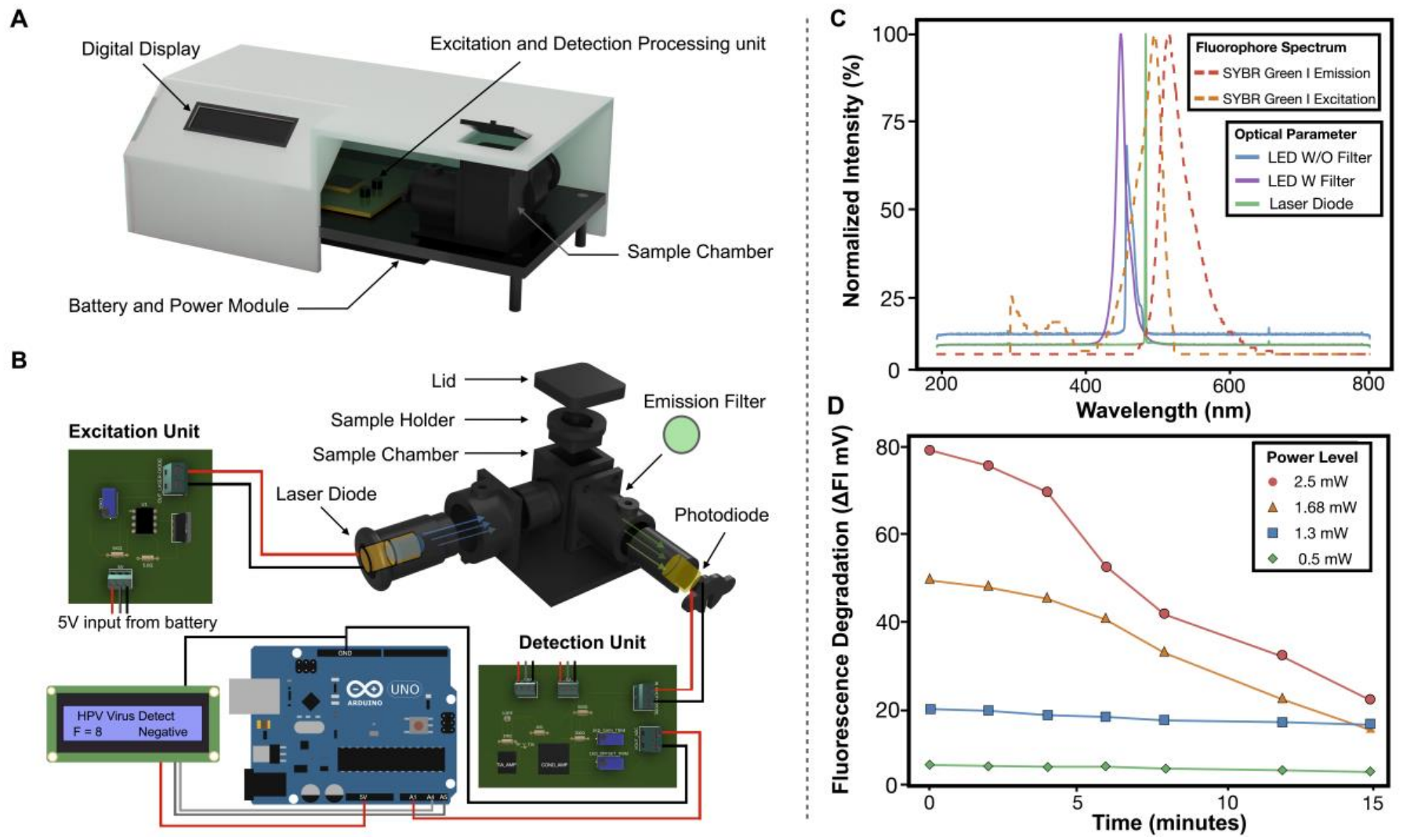
Design, optical characterization, and performance of the electro-optical device. (**A**) 3D overview of the fully assembled electro-optical device. (**B**) Schematic representation of the integrated electro-optical system, featuring the exploded sample chamber assembly, laser diode, excitation unit, photodiode detection path with an emission filter, custom signal-processing detection board, and Arduino UNO R3 microcontroller interface for signal processing. (**C**) Spectral compatibility analysis comparing the normalized intensity profiles of the evaluated excitation light sources against the SYBR Green I fluorophore excitation (∼497nm) and emission (∼520nm) range, showing the laser diodes’ superior spectral match (peak wavelength at 490.25nm). (**D**) Fluorescence signal degradation curves (ΔFI in mV) evaluated over a 15-minute operational window across varying input power levels (2.5mW, 1.68mW, 1.3mW, and 0.5 mW). While monitoring signal drift and photostability, the 2.5 mW excitation yielded the largest positive-to-negative signal difference (ΔFI), making it the optimal operating power for the electro-optical platform.

**Table 3.** Comparison of differential fluorescence intensity (ΔFI) across excitation light sources and varying power levels.

| **Power Level**<br>(mW) | **LED with Filter**<br>(ΔFI mV) | **LED without filter**<br>(ΔFI mV) | **Laser Diode**<br>(ΔFI mV) |
|---|---|---|---|
| 0.5 | 3 ± 0.1 | 2.6 ± 0 | 10.5 ± 0.5 |
| 1.3 | 9.5 ± 0.2 | 8.6 ± 0.1 | 21.5 ± 4.4 |
| 1.6 | 14.8 ± 0.4 | 13.3 ± 0.3 | 50.6 ± 2.2 |
| 2.5 | 34.2 ± 1.1 | 23.6 ± 0.6 | 79.8 ± 1.6 |

Following the selection of the laser diode, an excitation power optimization and degradation study was performed to balance maximum signal intensity against the risk of rapid fluorophore degradation. While higher optical power yields stronger initial voltage signals due to increased photon absorption, excessive power accelerates the permanent photochemical degradation of the dye. By monitoring the fluorescence signal decay over a continuous period (0 – 15 minutes) of exposure across varying power levels from 0.5 mW to 2.5 mW, 2.5 mW was established as the optimal operational power (**Figure 3D**). This choice maximizes the signal-to-noise ratio as well as the difference between the positives and negatives (ΔFI in mV) while ensuring the fluorescence signal remains stable and reproducible for a 10 to 15 second acquisition window. Even with 2 minutes of exposure, a loss of 6% was observed at 2.5 mW.

This fully enclosed EO device facilitates accurate initial DNA quantification and rapid endpoint detection of HPV 16 and 18 amplifications following the LAMP assay. Designed for point-of-care (POC) settings, the user-friendly platform enables direct (positive/negative) detection of HPV 16 and 18 without requiring external image processing. Furthermore, its integration with a mobile application and elimination of time-consuming agarose gel electrophoresis for post-amplification analysis and microvolume UV-Vis spectroscopy for DNA quantification streamline the overall diagnostic workflow, enabling rapid turnaround times from sample input to result.

### 3.4. Assay Characterization and Limit of Detection

The concentration and purity of DNA are crucial determinants of the sensitivity and specificity of the LAMP assay and EOD. We evaluated how initial DNA concentration affects the endpoint fluorescence of EOD. For this, the fluorescence of different known DNA concentrations with the intercalating fluorescent dye (SYBR Green I) was measured in terms of output voltage (mV vs. standard DNA concentration) (**Figure S6).** This indicates that fluorescent dyes (SYBR Green I) bind non-specifically to the initial DNA even without amplification. To eliminate elevated background fluorescence, we set a threshold of 26 mV (equivalent to 200 ng/µL; **Figure S6**), based on FI_NTC_ + 3SD, where FI_NTC_ is the fluorescence intensity of the no-template control. This will minimize the risk of false positives.

We hypothesize that background contaminants in eluted DNA affect assay sensitivity and specificity. LAMP reactions are synergistically interfered by impurities such as cellular debris, heme, immunoglobulin G (IgG), and residual extraction reagents. Primarily, these impurities inhibit *Bst* DNA polymerase resulting in hindered amplification and lowering the platform’s analytical sensitivity [16]. Conversely, non-target nucleic acids and high levels of background genomic DNA (bgDNA) can occasionally promote non-specific primer binding [15], produce false-positive results and directly compromising analytical specificity.

To overcome contaminant effects and background fluorescence of initial DNA, we incorporated a rapid DNA quantification step using the EO device before the LAMP assay. A quantitative readout of the eluted DNA was obtained using an established linear calibration curve (mV vs. standard DNA concentration). This pre-amplification quantification ensures that all sample inputs were within the safe operational working range (≤ 200 ng/μL). If it exceeded this range, we diluted the concentrated initial DNA to <200 ng/μL, which would reduces excessive bgDNA and dilutes contaminants, reducing false positives and negatives, as evidenced in **Table 4**. However, we observed a few false negatives, which we attribute to the limit of detection (LOD).

**Table 4.**
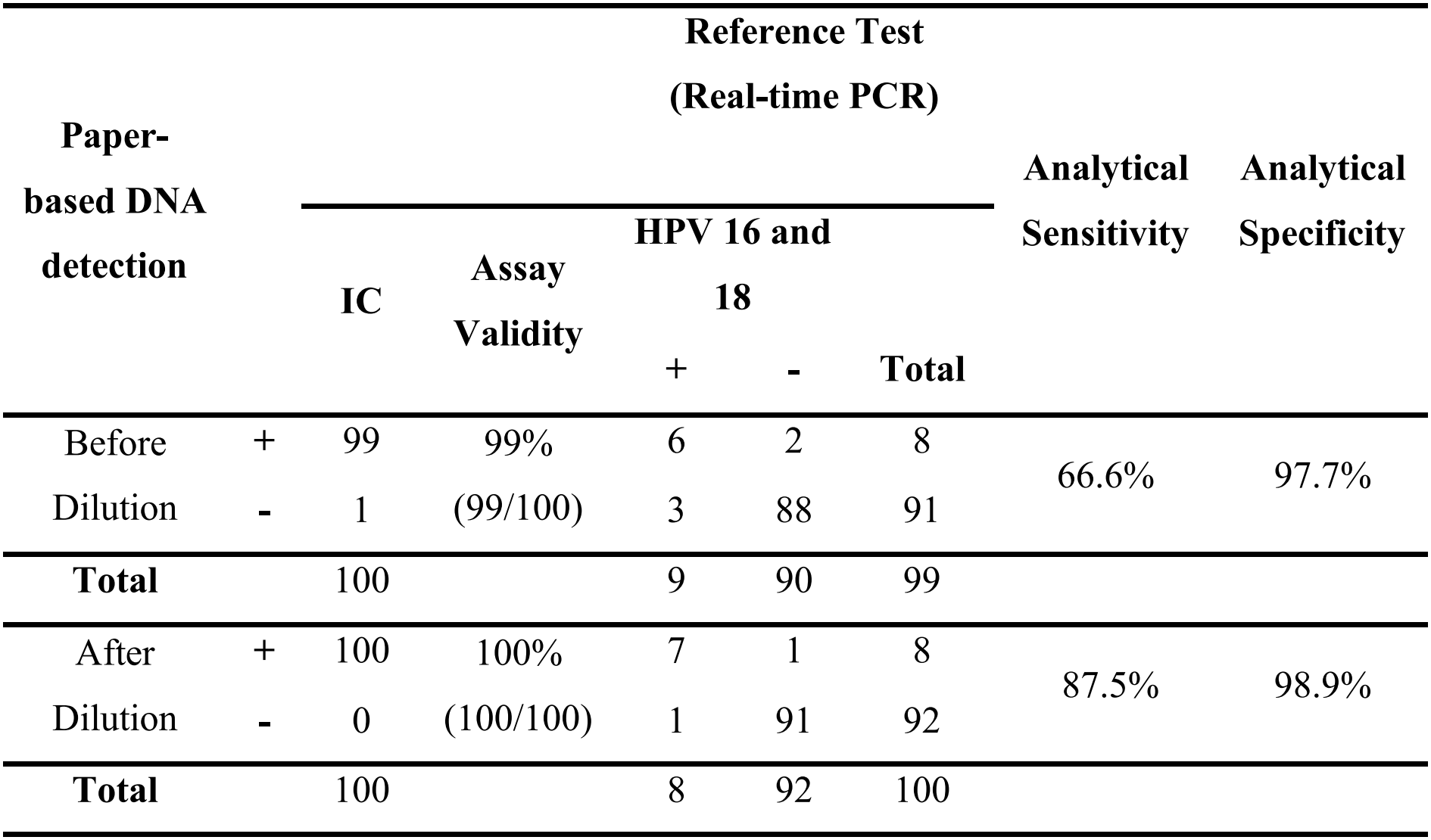
Performance of the PLAD platform before and after DNA dilution with proteinase K pretreatment.

To validate this, we assessed the analytical sensitivity of the LAMP assay for HPV16 and HPV18 by determining its limit of detection (LOD). HPV16/18 DNA was serially diluted to defined concentrations (10^0^ to 10^5^ copies/µL). Amplified dilutions produced bright green fluorescence with consistent high fluorescence signal intensity (∼120–125 mV), whereas negative controls at concentrations below 10^2^ copies/µL (10^0^ and 10^1^ copies/µL) displayed lower signal intensity (equivalent to background baseline levels (∼8–12 mV)). This establishes the analytical limit of detection (LOD) at 10^2^ copies/µL for both HPV16 and HPV18 **(Figure 4)**. The LAMP assay exhibited a higher LOD of 10^2^ copies/µL (100 copies/reaction - 1µL template DNA) compared to real-time PCR, which was 10^0^ copies/µL (10 copies/reaction - 10µL template DNA). The reported one false negative display higher Ct value in real-time PCR (Ct = 25), which corresponds to LOD 10^1^ copies/µL (**Figure S7**). This higher LOD for PLAD causes failure to detect HPV infections in patient samples with low viral loads. Meijer et al. established guidelines for HPV screening, dictates that any candidate assay must exhibit the potential to differentiate transient HPV infections and prevent unnecessary follow-up, ensuring clinical sensitivity and specificity [17]. We believe that a higher LOD of PLAD is advantageous for identifying patients with persistent HPV infection, which needs further rigorous clinical validation.

**Figure 4:**
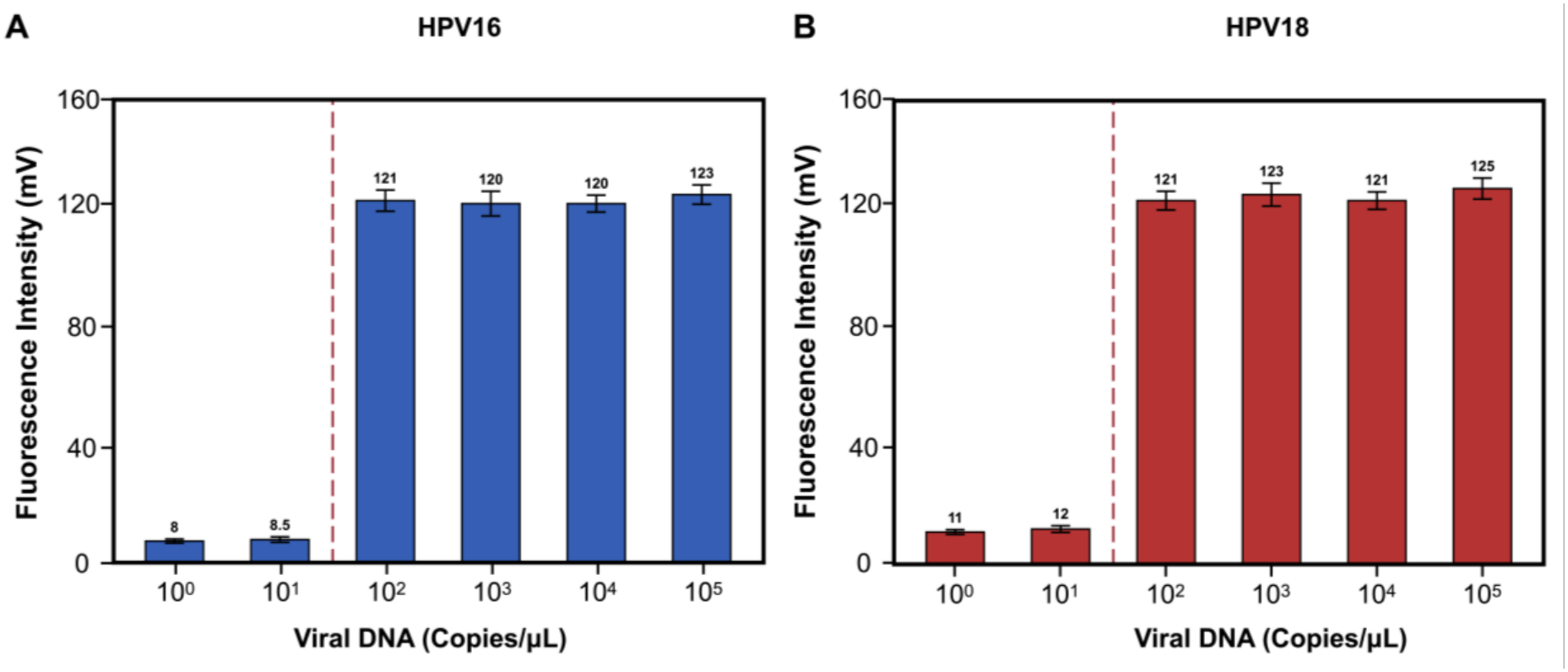
Quantitative evaluation of analytical limit of detection (LOD): **(A)** HPV16 and **(B)** HPV18. Fluorescence intensity (mV) is displayed across viral DNA target concentrations from 10^0^ to 10^5^ copies/µL. Both assays demonstrate an analytical LOD of 10^2^ copies/µL. Data are presented as mean ± SD (n = 5).

### 3.6. Analytical and Clinical validation of the PLAD platform

#### a) Comparison of PLAD and real-time PCR

Following the optimization of the DNA extraction protocol across three distinct pre-treatment methods (**Figure S8**), our findings suggest that combining centrifugation with a Proteinase K digestion step provided an improved DNA yield and purity. Along with optimal initial DNA concentration PLAD yielded reliable analytical performance. To validate the overall analytical performance of the PLAD platform using this optimized workflow, we evaluated a new set of clinical cohort (n = 461) against the gold-standard reference method (Real-Time PCR). Out of the total cohort, 8 samples yielded invalid LAMP amplification outcomes, corresponding to an assay validity rate of 98.2% (n = 453 valid comparative samples). Endpoint optical quantification of the LAMP assay was performed using the electro-optical device (**Figure 5A, B, C**). We determined optimal detection thresholds (∼53.5 mV for HPV16; ∼54.5 mV for HPV18) against Real-Time PCR controls using Youden’s J statistic as detailed in supplementary **section S1** (**Eqn. S2**). Signals at or above these cutoff values were designated as positive, and those below as negative.

**Figure 5:**
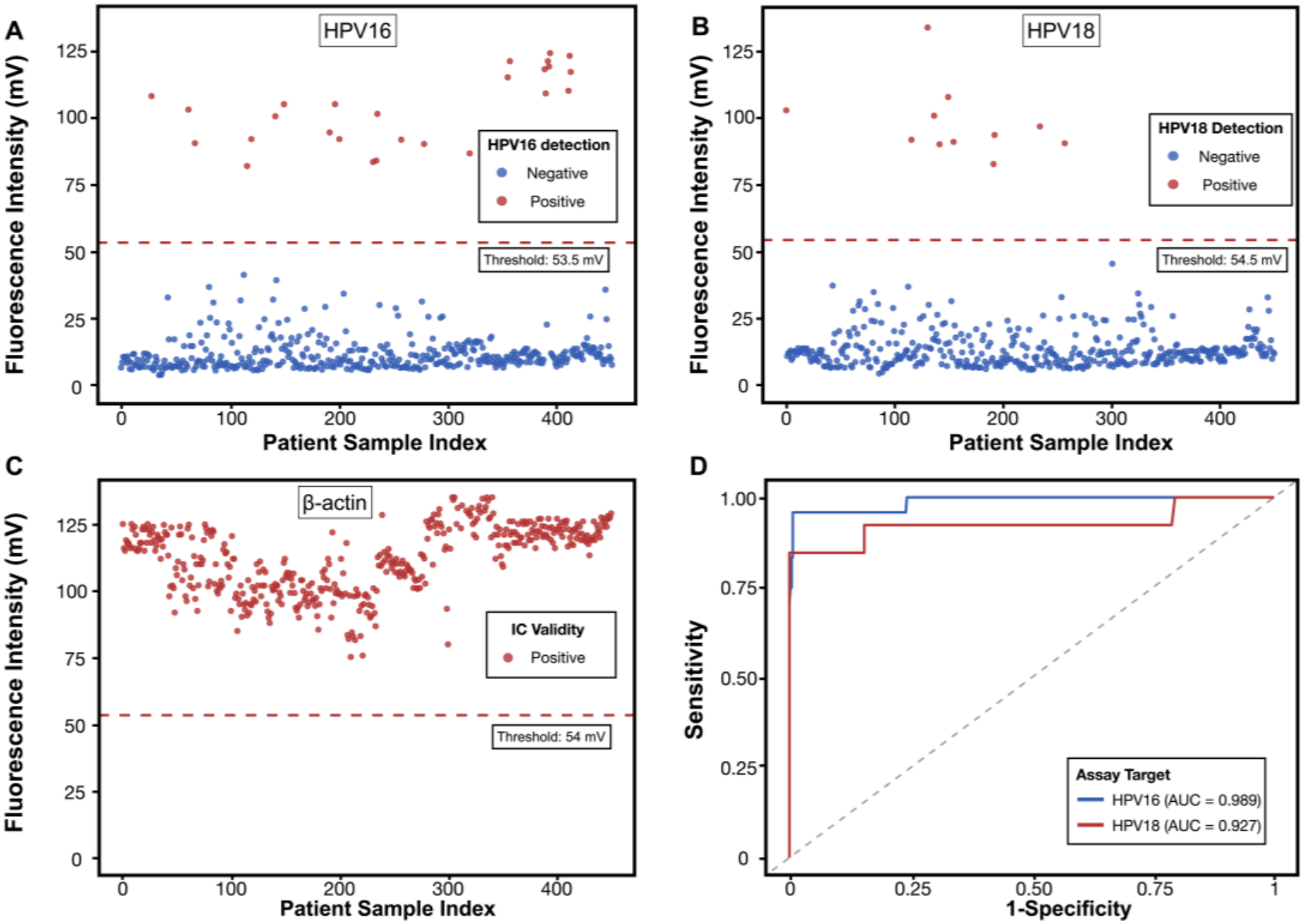
Electro-optical quantification and analytical accuracy of the PLAD platform across the clinical cohort (n = 453 valid samples). (**A**) Scatter plot of fluorescence intensity (mV) for HPV16 detection across patient samples, threshold of 53.5 mV (red dashed line) to classify positive (red) and negative (blue) outcomes. (**B**) Scatter plot of fluorescence intensity for HPV18 detection across patient samples using a threshold of 54.5 mV. (**C**) Control assay evaluation using the internal reference target (β-actin), showing robust amplification across clinical samples above the 54 mV threshold. (**D**) Receiver Operating Characteristic (ROC) curve analysis comparing the PLAD platform against gold-standard real-time PCR reference results, demonstrating high area under the curve (AUC) performance for HPV16 (AUC = 0.988) and HPV18 (AUC = 0.927).

The analytical outcome yielded highly reliable results (**Figure 6A**). For HPV16 detection, PLAD achieved a sensitivity of 95.83%, specificity of 99.30%, positive predictive value (PPV) of 88.46%, and negative predictive value (NPV) of 99.70%, accompanied by an overall accuracy of 0.9930 and a high area under the curve (AUC) of 0.9886, displaying excellent discriminative ability. Comparably, HPV18 detection yielded a sensitivity of 84.60%, a specificity of 100.00%, a PPV of 100.00%, and an NPV of 99.50%, with an overall accuracy of 0.9955 and an AUC of 0.9272 (**Figure 5D**). Analysis of the false-negative cases revealed that they display high Ct values in real-time PCR (Ct = >25), confirming that missed detections were restricted to samples with low copy numbers lesser than the PLAD’s limit of detection. To assess classification balance and agreement, robust concordance metrics were established: HPV16 had a Cohen’s kappa of 0.91 and a Matthews correlation coefficient (MCC) of 0.9162, whereas HPV18 had a Cohen’s kappa of 0.9144 and an MCC of 0.9178. Together, these high statistical metrics confirm the robust reliability and high clinical suitability of the PLAD platform.

**Figure 6.**
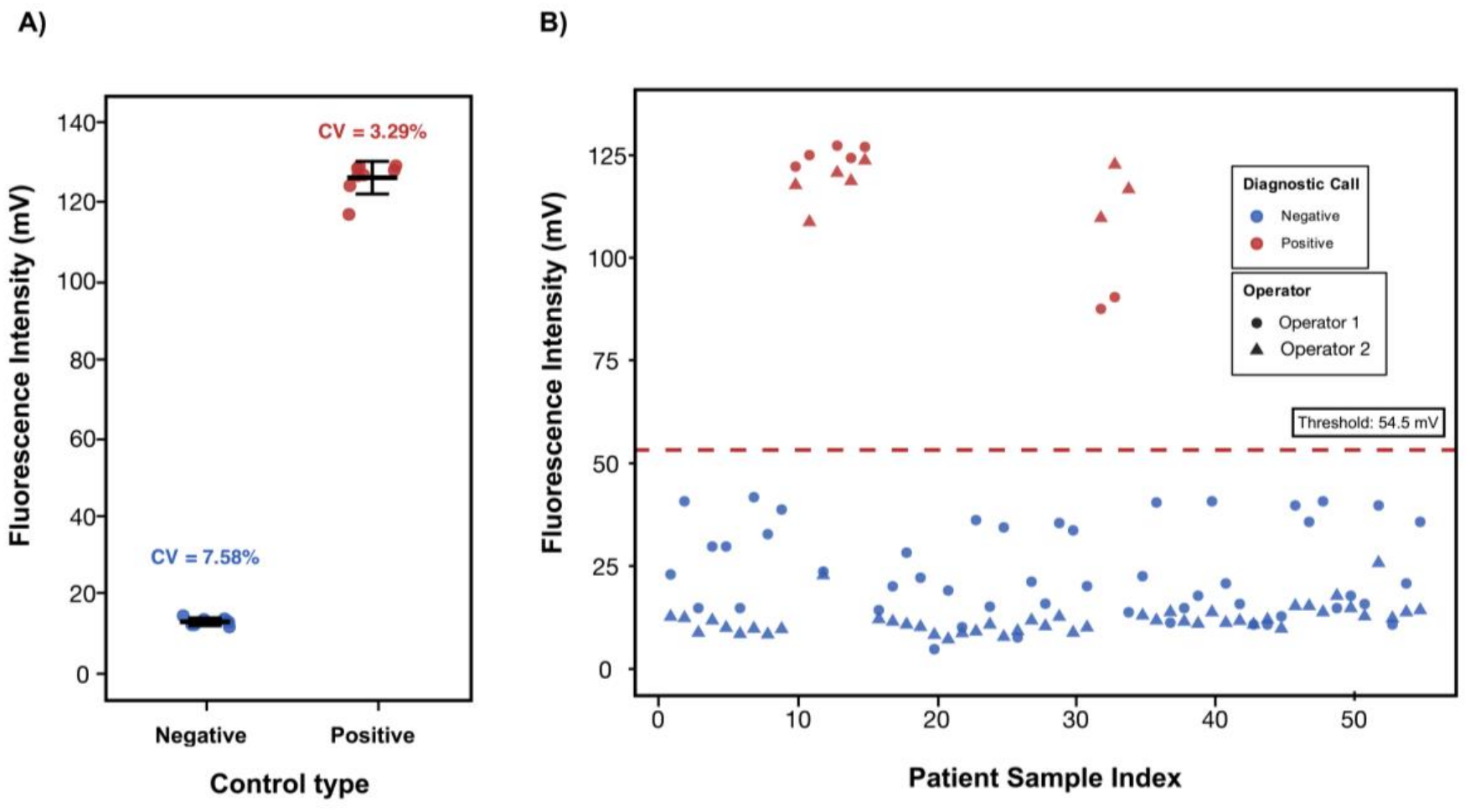
Evaluation of platform reproducibility and precision. **(A)** Intra-operator repeatability was evaluated across eight technical replicates (n=8) for positive control (HPV18) and negative template controls, yielding low coefficient of variation (3.29% and 7.58% with 100% qualitative concordance. (**B**) Inter-operator reproducibility assessed across n = 55 blinded clinical samples independently tested by two operators, demonstrating high overall agreement (98.18%, κ=0.923).

#### b) Intra and Inter-operator reproducibility

The intra-operator reproducibility of the PLAD platform was evaluated across technical replicates (n=8). For qualitative determination of analytical outcomes, the assay achieved 100.00% analytical concordance (8/8 positive calls for PC and 8/8 NTC), exhibiting zero false-positive and false-negative calls. Together, quantitative signal readouts demonstrated high precision, yielding a mean signal of 126.03 ± 4.15 (%CV=3.29%) for the positive control and 13.34 ± 1.01 (%CV=7.58%) for the negative control. These results fall under the standard threshold of %CV<10%, confirming strong intra-operator repeatability and high baseline stability (**Figure 6A**).

The inter-operator reproducibility of the platform was independently evaluated by two operators on a blinded set of n = 55 clinical samples. The assay exhibited a high overall percent agreement of 98.18% (54/55 concordant calls), with a positive percent agreement of 87.50% (7/8) and a negative percent agreement of 100.00% (47/47). The experimental reliability between the operators was evaluated via Cohen’s kappa, yielding κ = 0.923, demonstrating high level of agreement between operators and confirming the robustness of the diagnostic workflow for decentralized point-of-care implementation (**Figure 6B**).

#### c) Clinical sensitivity and specificity

The primary challenge in cervical cancer screening is an optimal balance between identifying high-grade lesions and avoiding overdiagnosis. Typically, high analytical sensitivity tests detect ultra-low viral loads; however, this hypersensitivity often identifies latent HPV infections in patients without any histological abnormalities (<CIN2), which the host immune system can clear without posing a serious health threat [8].

To address the limitations of overdiagnosis without compromising diagnostic safety, point-of-care molecular platforms must calibrate their detection thresholds to match disease progression into cancer (≥CIN2) rather than baseline viral presence. Current international screening guidelines and regulatory frameworks have not established a single quantitative viral copy number cut-off across all diagnostic modalities. However, this varies between several clinically approved assays. Established clinical screening benchmarks, such as the FDA-approved Hybrid Capture 2 (HC2) assay, set a clinical cutoff of 5,000 viral copies to optimize clinical specificity for high-grade cervical intraepithelial neoplasia (≥CIN2) and prevent overdiagnosis of latent HPV infections [18,19]. Also, WHO has established guidelines adapted from Meijer’s criteria for determining the clinical performance that can be derived by comparing the candidate’s assay to an HPV IVD-approved assay as a standard comparator for histologically confirmed samples. The candidate assay must demonstrate a relative clinical sensitivity of >90% and specificity of >98% [17].

The PLAD platform detected 29 patients positive for HPV16/18 infection (**Figure S9**), which was benchmarked with real-time PCR results. Of the 29 infected patients, we followed up 11 for colposcopy. Among them, 6 were advised to undergo a biopsy, and 2 were identified to have high-grade precancerous lesions (≥CIN2). These were promptly confirmed because HPV screening was adopted as the primary screening method. An additional 41 patients were also subjected to colposcopy-mediated biopsy based on VIA test results. However, these patients were found to be either negative or to have CIN-1. These outcomes indicated that conventional screening methods trigger unnecessary follow-ups and invasive biopsy procedures, whereas HPV screening might offer accurate detection of pre-cancerous lesions, minimizing the issue of overdiagnosis. Participant groups involving various clinical examinations were outlined as a detailed workflow in accordance with the STARD guidelines (**Figure S10**).

In our histologically confirmed sample cohorts (n=47), both the PLAD platform and reference real-time PCR demonstrated 100% relative clinical specificity in identifying low-grade lesions, capturing all <CIN2 cases (n = 5/45; **Figure 7B-I**). Furthermore, in the high-grade cervical intraepithelial lesion cohort (≥ CIN2, n = 2), both reference real-time PCR and the PLAD platform detected the same positive cases (2/2), achieving complete concordance and a relative clinical sensitivity of 100% (**Figure 7B-II**). This confirms that our platform retains complete diagnostic fidelity for precancerous lesions.

**Figure 7:**
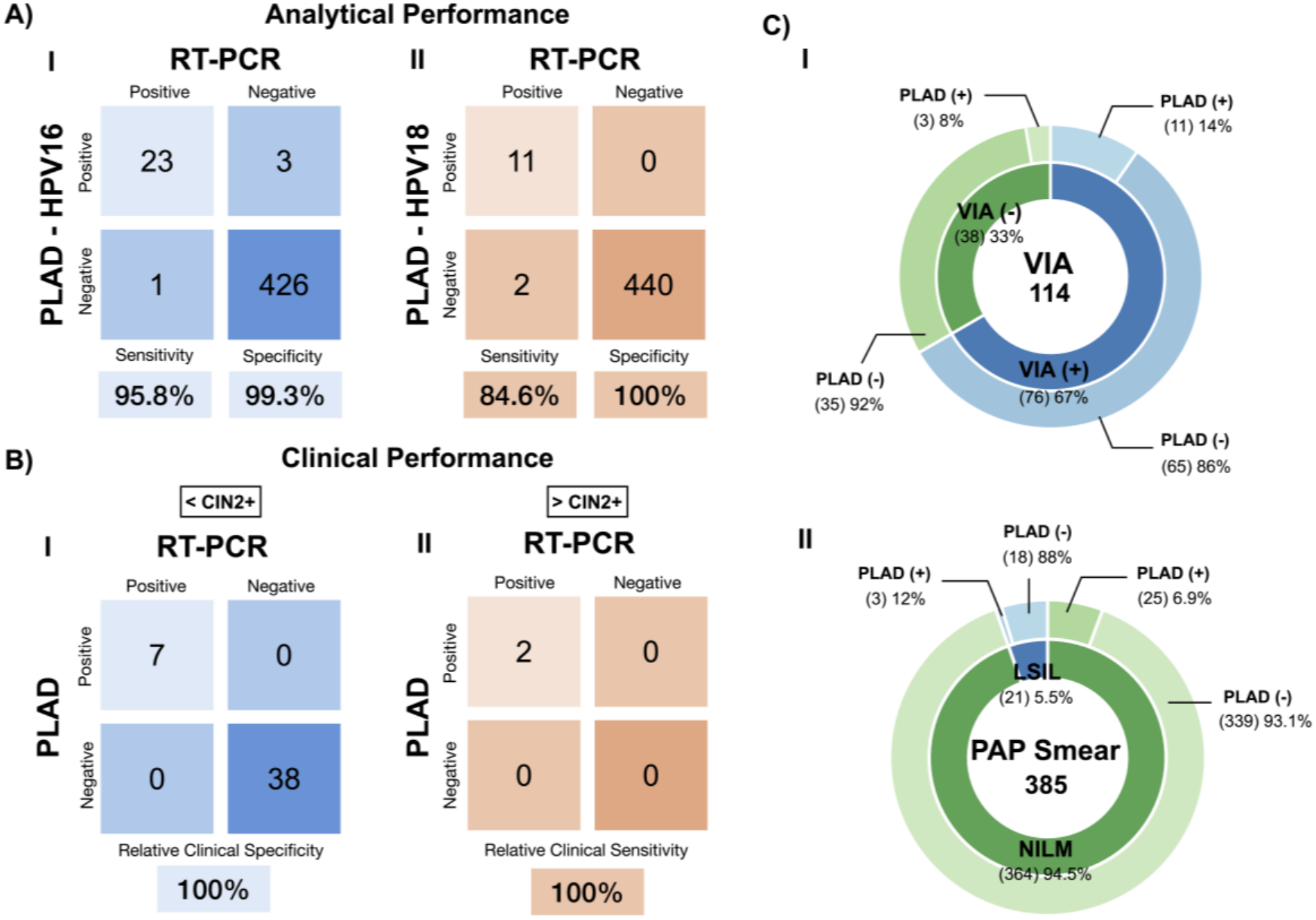
Clinical validation and diagnostic concordance of the PLAD platform against gold-standard laboratory methods. (**A)** Confusion matrices comparing the PLAD platform with reference standard real-time PCR for **(I)** HPV16 (n = 23 true positives, n = 426 true negatives) with diagnostic sensitivity (95.8%) and specificity (99.3%), and **(II)** HPV18 (n = 11 true positives, n = 440 true negatives), yielding diagnostic sensitivity (84.6%) and specificity (100%). (**B)** Evaluation of relative clinical sensitivity and specificity across histological risk grades: **(I)** <CIN2 (100% relative sensitivity) and **(II)** ≥CIN2 (100% relative specificity). **(C)** Nested doughnut chart displays the concordance analysis against clinical screening benchmarks: **(I)** VIA-screened cohort (N = 114), showing PLAD platform classification in VIA (+) (67%) and VIA (-) (33%) groups, and **(II)** Cytology-screened cohort (n = 385), displaying HPV classification within LSIL (5.5%) and NILM (94.5%) across samples.

#### D) Comparison of PLAD with conventional clinical screening VIA and LBC

To benchmark the clinical performance of the PLAD platform against conventional screening techniques, a cohort of 114 cervical specimens was evaluated using VIA alongside reference real-time PCR. In this cohort, about 66.66% of the patients were observed to be positive for VIA, and the remaining 33.33% of the patients were screened as negative for VIA tests. However, molecular detection of HPV using the PLAD platform and real-time PCR revealed that only 14.47% of the VIA-positive samples were infected with high-risk HPV16/18. The remaining cases were likely VIA false positives caused by non-specific, non-cancerous cervical changes (**Figure 7C-I**). Conversely, among the VIA-negative cohort, 7.89% were found to be positive for HPV infection. This underscores the limited specificity of VIA, which leads to elevated false-positive rates and unnecessary colposcopy referrals, and a notable false-negative margin that misses active HPV infections, aligning with WHO guidelines prioritizing molecular HPV DNA detection as the primary screening standard.

In parallel, about 385 patient samples were considered for the Liquid-Based Cytology test (Papanicolaou Smear) and were compared with our PLAD platform along with real-time PCR (**Figure 7C-II**). Our platform identified 25 individuals (6.9%) with high-risk HPV infections among 364 individuals with normal cytology (No Epithelial Lesion or Malignancy, NILM). Furthermore, three individuals (14.2%) tested positive for high-risk HPV by both PLAD and real-time PCR, among 21 individuals who had Low-Grade Squamous Intraepithelial Lesions (LSIL). Notably, no patients in this group were diagnosed with high-grade squamous intraepithelial lesions (HSIL). Two women who was histologically identified as >CIN2 showed positive for HR-HPV in both PLAD and real-time PCR whereas NILM in LBC. False negative LBC (NILM) is due to random surface sampling missing the cell collection from the transformation zone and the lower sensitivity of cytology relative to HPV detection.

Traditional screening technologies such as VIA and LBC remain popular in LMIC due to their low operating costs; however, they have critical limitations. VIA suffers from significant subjectivity in visual morphological evaluation by healthcare practitioners, which leads to higher false-positive rates and unnecessary therapeutic interventions. While LBC has greater specificity, it typically fails to identify early stages of infections, increasing the risk of progression and resulting in delayed diagnosis. Our integrated PLAD platform addresses these conventional bottlenecks by reducing subjective visual bias, minimizing diagnostic suggestions, and providing objective, clinically relevant sensitivity and specificity.

## Conclusion

In this study, we developed and clinically validated the PLAD platform, an integrated POC system combining paper-based DNA extraction, isothermal LAMP amplification, and electro-optical detection for high-risk human papillomavirus (HPV16/18) screening. Using our systematic optimization we increased the assay validity (52% to 99%) with the help of centrifugation, analytical specificity (59.1% to 97.7%) by incorporation of proteinase K. The optimization of initial DNA concentration provided increase in sensitivity (66.6% to 87.5%). Integrating the EO device for both initial DNA quantification and rapid endpoint detection accelerates the sample-to-answer timeline to <1 hour.

We evaluated the PLAD platform across 461 clinical samples, demonstrating high concordance with reference real-time PCR (MCC > 0.91). Analytical sensitivity and specificity were >95% for HPV16, and 84.6% sensitivity and 100% specificity for HPV18. Crucially, the platform detected all histologically confirmed high-grade lesions, achieving 100% relative clinical sensitivity (≥CIN2, n = 2/2) while maintaining 100% relative specificity in ruling out low-grade lesions (<CIN2, n = 5/45). Thus, the platform bypasses the unnecessary overdiagnosis bottleneck of low-grade infections while maintaining robust analytical and clinical sensitivity and specificity. This platform has the potential to serve as a reliable, decentralized diagnostic platform for primary HPV DNA screening in resource-limited and field-deployable clinical settings, directly aligning with global cervical cancer elimination strategies. Though it is demonstrated for HPV16/18 detection, PLAD is a potential diagnostic platform for detecting other target nucleic acids related to infectious diseases in POC settings.

## CRediT authorship contribution statement

M.A.S. and S.G. conceptualized the research. M.A.S. and S.G. designed the experiments. M.A.S., S.A.S., K.P., and N.R.D. performed the experiments. S.C., K.V., V.S.K., V.A., and R.M. performed sample collection and contributed to clinical validation. S.B.N. Supervised and conceptualized the development of Electro-optical device. D.S. development and optimization of Electro-optical device. M.A.S. and S.G. analyzed data. S.P. and R.K. secured funding and supervised and administered the project. M.A.S., S.A.S., and S.G. wrote the original draft. All authors reviewed and edited the final manuscript.

## Ethical Considerations

Ethical approval was obtained from the Institutional Ethics Committee (IIT Madras Approval No: IEC/2024-02/PS/06, Madras Medical College Approval No: IEC-MMC/Approval/06042025), and written informed consent was secured from all participants prior to sample collection.

## Data Availability

All data produced in the present study are available upon reasonable request to the authors

## Acknowledgement

The authors acknowledge Syngene International Ltd. for providing financial support through its Corporate Social Responsibility (CSR) initiative. We extend our sincere thanks to Dr. Swapnil Meshram and Mr. Gopalakrishnan M for their assistance with the design of the electro-optical device. We are also grateful to the Central Workshop at IIT Madras for their assistance in fabricating the 3D-printed device, and to all staff and clinicians from the Institute of Obstetrics and Gynaecology, Egmore, for their assistance with sample collection.

